# A wavelet-based R-peak detection algorithm for preterm infants

**DOI:** 10.64898/2026.12.17.26370822

**Authors:** Robert Halliday, Jessica Rahman, Sankalp Khanna, Murray Hinder, Sabrina Schaly, Alistair McEwan, Mark Tracy

## Abstract

R-peak detection of electrocardiogram (ECG) signals forms the basis of heart rate variability analysis, yet established algorithms show reduced performance and execution speed in preterm infant data, limiting real-time implementation. This study develops and evaluates a novel R-peak detection algorithm against 15 published implementations using two preterm datasets. Fourteen infants from the NICU at Westmead Hospital (Westmead) and 10 from the Preterm Infant Cardio-Respiratory Signals (PICS) database at the University of Massachusetts Memorial Health Care (UMass) were included.

The Halliday algorithm was compared with benchmark implementations using F1 score and processing speed. On the Westmead dataset, the Halliday algorithm achieved an F1 score of 0.986 (95% CI 0.969-1.000) and a processing speed of 30.25 (95% CI 26.09-34.42) million samples/second and on the PICS dataset, an F1 score of 0.924 (95% CI 0.887-0.961) with a processing speed of 54.37 (95% CI 38.25-70.50) million samples/second.

The Halliday algorithm provides a novel approach optimised for preterm infants. It demonstrates a balance of accuracy and speed relative to the 15 comparison methods by maintaining both high detection accuracy and substantially higher execution speed. These findings highlight the importance of balancing accuracy and computational efficiency for real-time ECG analysis in neonatal monitoring contexts.

## Introduction

Automated detection of R-peaks in electrocardiogram (ECG) signals is a fundamental step in cardiac signal analysis, underpinning applications such as heart rate estimation and heart rate variability analysis. Despite more than four decades of development, many existing algorithms continue to exhibit limitations in accuracy, robustness to noise, and computational efficiency [1]. Several widely used approaches rely on multi-stage processing pipelines involving filtering, feature enhancement, and adaptive thresholding, which may not be well suited to real-time applications requiring low-latency, single-pass analysis.

Early algorithms, such as Pan-Tompkins, employ bandpass filtering and derivative enhancements to identify QRS complexes [2]. They adopt a process of filtering to remove noise, various methods of enhancing peaks and adaptive setting of threshold parameters to overcome wandering baseline signals [2] [3] [4]. Further development added techniques to enhance peaks such as Hilbert and wavelet transforms [5] [6, 7]. These methods often achieve high performance but require careful parameter tuning and performance can quickly degrade due to noise or signal variability.

More recent algorithms have employed approaches which improve detection performance but add computational complexity which may limit their usability in real-time deployments [8] [9] [10] [11] [12] [13] [14]. Machine learning techniques, such as convolutional neural networks, have improved precision [15, 16], however, little information is provided regarding computational burden.

Most algorithms were developed for use with adults who have a much slower and less variable heart rate (60-100 beats/min) compared to preterm infants (average of 160 beats/min) [17]. This variation adds a challenge to the development of a suitable algorithm since it requires automatic adjustment of hyperparameters to “tune” the algorithm for each individual signal. Many existing detection algorithms were developed and validated using adult ECG data and may therefore not be optimally configured for the shorter R-R intervals and differing signal characteristics observed in neonatal populations. This mismatch can lead to increased detection error and reduced robustness without additional parameter tuning. Consequently, there remains a need for a high-performance, accurate algorithm that can deal with unfiltered ECG data suitable for use in a preterm population.

These limitations highlight the need for an R-peak detection algorithm that achieves high detection accuracy with computational efficiency to enable real-time analysis. The algorithm should be implementable in a streaming framework, require minimal pre-processing, and adapt to varying signal conditions without extensive parameter tuning. A novel R-peak detection algorithm, designed for use in preterm infants, was developed and benchmarked for speed and accuracy against 15 published implementations.

## Methods

### Datasets

The Halliday algorithm was tested on two ECG datasets (Table 1) and compared with 15 previously published algorithms in a manner similar to Rahman et al [18]. The first set consisted of signals collected from 14 preterm infants who were cared for in the neonatal intensive care unit (NICU) at Westmead, a subset of the de-identified dataset described by Jani et al [19] collected at 1,000 Hz from IntelliVue modules attached to MP70 bedside monitors (Philips Medical Systems) (Ethics approval 2021/ETH00824). These were infants less than 32 weeks gestation admitted to the NICU. The dataset included annotations of the “true” location of R-peaks which were determined initially using the HRV 2.0 module of LabChart® (AD Instruments, Dunedin, New Zealand). The results were inspected by a single researcher who manually inserted missed peaks and adjusted erroneous peaks followed by review by a specialist neonatologist.

**Table 1.** Dataset characteristics.

| Database | Number of beats | Number of records | Average record length (Hours) | Total time (Hours) | Sampling frequency (Hz) |
|---|---|---|---|---|---|
| Westmead | 464,380 | 14 | 3.3 | 46.5 | 1,000 |
| PICS | 3,797,493 | 10 | 43.1 | 431 | 500 (n=8)<br>250 (n=2) |

The second dataset was the publicly available PICS database [20]. Signals were collected from 10 preterm infants at either 250 Hz or 500 Hz. An annotation file was included for each signal which held the location of the “true” R-peaks. These were obtained by calculating peak-to-peak R-R intervals using a modified Pan-Tompkins algorithm and visually removing artefacts due to movement, disconnection, or erroneous peak detection.

### Algorithm

Many previous algorithms, particularly those published some years ago, placed a strong emphasis on pre-processing in order to filter noise including that produced by mains (powerline) interference [14]. The progress achieved in bedside cardiac monitors over the years has delivered high-quality signals that diminish the need for digital filters. Examination of the Westmead signals found very little noise that would benefit from digital filters. Instead, the major problems with signals were intermittent disconnection and a wandering baseline due to movement. Given that there was considerable computational overhead involved with the application of pre-processing, this step was removed from the detection pipeline.

The primary goals for this algorithm were accuracy, speed and a “one pass” approach that did not require re-reading the input data. The approach is illustrated in Figure 1. This was best achieved by using sliding windows of analysis that moved over the input. The window is a parameter of the algorithm and can be set as desired. For this analysis, the window was set to contain 5,000 ECG values which corresponded to 5, 10 or 20 seconds depending on the sampling rate of the input signal. Once a “window” was analysed then new data could be acquired into the analysis buffer and the old data discarded. There was no overlapping of windows; however, the position of the last detected beat was retained for use in calculating the R-R interval of the first detected beat in the new window.

**Figure 1.**
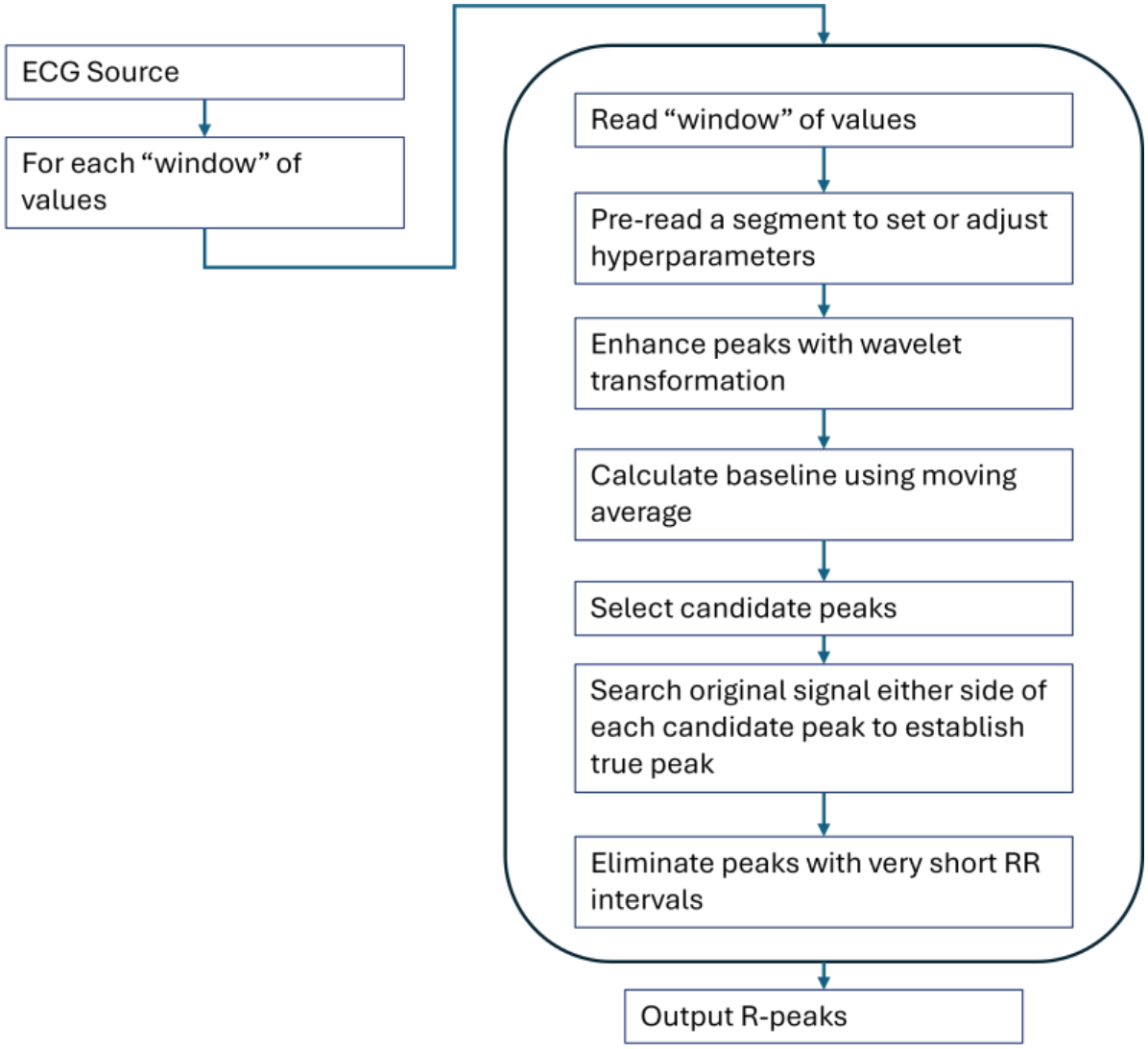
Algorithm sequence.

Each analysis window then went through a process of peak enhancement which was implemented using a second order Haar discrete wavelet transform [21]. Simple wavelet transformations are very computationally efficient. The next task was to detect a peak that had a voltage greater than a specified threshold. Setting the threshold by either fixed or re-estimated hyperparameters is important in dealing with variations in voltage. The algorithm “pre-reads” data at the beginning of operation to best estimate appropriate thresholds to use for peak detection. These parameters are then updated regularly as the algorithm proceeds.

A 10-sample moving average was used to overcome the wandering baseline, which was a frequent occurrence. Candidate peaks were then assigned when signal voltage exceeded the specified threshold above this average baseline.

Once the candidate peaks were determined in the transformed signal, a search window of ±15 samples around the timestamp of the candidate peak was calculated and this interval searched for the maximum peak in the original signal. Consequently, the peak from the original signal is accurately established as opposed to delivering an approximation from a signal that may have been downsampled by a factor of 4 or more depending on the order of wavelet transformation.

An additional step enforces a refractory period that is set at 200 ms by default. A shorter interval than this would correspond to a heart rate of more than 300 beats/min which would only occur in the case of tachyarrhythmia. Any potential QRS that is detected within the refractory period is suppressed. This also helps reduce the number of false positives that might otherwise arise from erroneously allocating an R-peak to a tall T wave.

The initial algorithm parameters were developed from an independent data set and not either the PICS or Westmead datasets used in this study.

### Benchmark algorithms

Fifteen published benchmark algorithms were applied to each dataset alongside the Halliday algorithm [2] [4] [22] [8] [9] [23] [10] [11] [12] [24] [13] [3]. The algorithms were available as part of the NeuroKit2 [14] and BioSPPy [25] Python libraries. Each of the signals was pre-processed using the default NeuroKit2 pre-processing function which applied a 0.5 Hz high-pass fifth-order Butterworth filter followed by powerline filtering. All of the benchmark algorithms were executed under identical processing conditions. The sampling rate for each file was passed as a parameter to accommodate the varying sample rate in the PICS database. For each algorithm and recording, an output file was generated containing detected peak locations (ms), the execution time and the number of signal data points.

All of the processing was undertaken on the same workstation, with no other user applications running. Timing of execution was isolated to the code that executed the algorithm. Data were loaded and pre-processed into vector arrays held in memory prior to commencing timing. The timer was stopped as soon as the algorithm code was complete prior to any other code being executed. This was designed to isolate the timing from the influence of disk read or write speed. The execution was single threaded.

Matching files were generated using the Halliday algorithm for each of the dataset files and placed alongside the benchmark files for scoring. The algorithm did not make use of any pre-processing.

Once these files were generated, a scoring algorithm was applied which compared each generated file with the corresponding true peak locations from the appropriate matching annotations files. A match was declared if the predicted peak was within 25 ms of the true peak. Previously published performance studies have tended to use much broader tolerances for matching with some up to 200 ms and others around 40-60 ms [4, 7].

### Implementation

The algorithm was implemented using the C# language and run in a .NET environment. However, the algorithm is not dependent on specific C# language features or .NET environment facilities. C# was chosen because it adapts easily to an asynchronous model, which assists in developing a real-time application.

All of the assessments were made on a portable workstation (Dell Precision Workstation 7780 - Intel Core i9 up to 5.5 GHz, 24 cores, 64GB RAM, 1TB SSD NVMe Gen 4 7.5 GB/s). The operating system was Windows 11. Python 3.13.14 was installed with modules (numpy 2.5.5, pandas 3.1.2, BioSPPy 2.2.4, NeuroKit2 0.3.0). C# modules were run on .NET Framework 4.7.2.

### Processing speed

Processing performance was evaluated by measuring the execution time of each algorithm for each recording. Speed was expressed as the number of processed samples/second, scaled to millions of samples/second. Mean processing speed and 95% confidence intervals were calculated across all recordings.

#### Evaluation framework

Algorithm performance was assessed by comparing detected R-peak locations against reference annotations for each recording. A detected peak was classified as a true positive (TP) if it occurred within ±25 ms of a reference annotation. A false positive (FP) was defined as a detected peak with no corresponding annotation within this window, and a false negative (FN) was defined as an annotated peak without a corresponding detected peak. Each annotation was matched to at most one detected peak, and each detected peak to at most one annotation (nearest-neighbour matching within ±25 ms).

Additional detections within the window were counted as false positives.

F1 scores were calculated for each recording prior to aggregation for each algorithm and dataset. The calculation was as follows:

Sensitivity (Se) = TP / (TP + FN)

Positive Predictive Value (PPV) = TP / (TP + FP)

F1 score = 2 × (PPV × Se) / (PPV + Se)

### Statistical analysis

All statistical analyses were performed using R (version 4.5.1) [26]. Performance metrics were calculated for each recording and summarised for each dataset and algorithm using means and confidence intervals. Confidence intervals (CIs) for proportion-based metrics were estimated using t-based intervals. CIs were truncated at 1.000. Comparisons are descriptive only with no formal hypothesis testing.

## Results

### Processing speed

Execution speed varied substantially across the evaluated algorithms (Table 2). For the Westmead dataset, the Halliday algorithm exhibited the highest processing speed at 30.25 (95% CI 26.09-34.42) million samples/second. The Pan-Tompkins algorithm had a processing speed of 15.57 (95% CI 15.30-15.83) million samples/second, or about 50% of the speed. All other algorithms were less than one third of the speed.

**Table 2.** Processing Speed of algorithms (million samples/second)

| ***Processing Speed<br>(million samples/second)*** |  | ***PICS Dataset*** |  | ***Westmead Dataset*** |  |
| ***Algorithm*** | ***Implementation*** | ***Mean*** | ***CI*** | ***Mean*** | ***CI*** |
|---|---|---|---|---|---|
| *Halliday* | *-* | ***54.37*** | *[38.25, 70.50]* | ***30.25*** | *[26.09, 34.42]* |
| *Pan-Tompkins* | *NeuroKit2* | *19.89* | *[17.58, 22.19]* | *15.57* | *[15.30, 15.83]* |
| *Kalidas* | *NeuroKit2* | *13.22* | *[12.32, 14.12]* | *8.36* | *[8.04, 8.68]* |
| *Gamboa* | *NeuroKit2* | *12.53* | *[10.53, 14.53]* | *7.92* | *[7.23, 8.60]* |
| *NeuroKit2* | *NeuroKit2* | *9.56* | *[8.16, 10.96]* | *7.43* | *[7.14, 7.71]* |
| *Gamboa* | *BioSPPy* | *7.03* | *[5.14, 8.92]* | *7.91* | *[6.97, 8.84]* |
| *Hamilton* | *NeuroKit2* | *2.52* | *[1.92, 3.12]* | *1.77* | *[1.74, 1.81]* |
| *Rodrigues* | *NeuroKit2* | *2.29* | *[2.26, 2.33]* | *1.42* | *[1.41, 1.44]* |
| *Nabian* | *NeuroKit2* | *0.87* | *[0.85, 0.88]* | *0.41* | *[0.40, 0.41]* |
| *Martinez* | *NeuroKit2* | *0.71* | *[0.49, 0.92]* | *0.67* | *[0.54, 0.80]* |
| *Elgendi* | *NeuroKit2* | *0.66* | *[0.64, 0.68]* | *0.36* | *[0.35, 0.37]* |
| *Engzee* | *BioSPPy* | *0.20* | *[0.16, 0.23]* | *0.22* | *[0.21, 0.22]* |
| *Christov* | *NeuroKit2* | *0.15* | *[0.15, 0.16]* | *0.08* | *[0.08, 0.08]* |
| *Zong* | *NeuroKit2* | *0.13* | *[0.12, 0.13]* | *0.05* | *[0.05, 0.05]* |
| *Christov* | *BioSPPy* | *0.06* | *[0.05, 0.07]* | *0.05* | *[0.04, 0.05]* |
| *Promac* | *NeuroKit2* | *0.06* | *[0.06, 0.06]* | *0.03* | *[0.03, 0.03]* |

A similar pattern emerged in the PICS dataset, with the Halliday algorithm achieving a throughput of 54.37 (95% CI 38.25-70.50) million samples/second. Comparatively, the Pan-Tompkins and Kalidas algorithms demonstrated a speed of 19.89 (95% CI 17.58-22.19) and 13.22 (95% CI 12.32-14.12) million samples/second. The majority of algorithms (n=12) only reached 20% or less of the processing speed exhibited by the Halliday algorithm.

Processing speed in samples/second was higher on PICS than on Westmead for most methods, including Pan-Tompkins. This reflects the higher sampling rate of Westmead (1,000 Hz vs 250/500 Hz): the filter, window, and decomposition parameters are defined in time, so the computation per sample increases with sampling rate.

### Detection performance

Detection performance, as measured by the F1 score, varied considerably between algorithms and across datasets (Table 3).

**Table 3.**
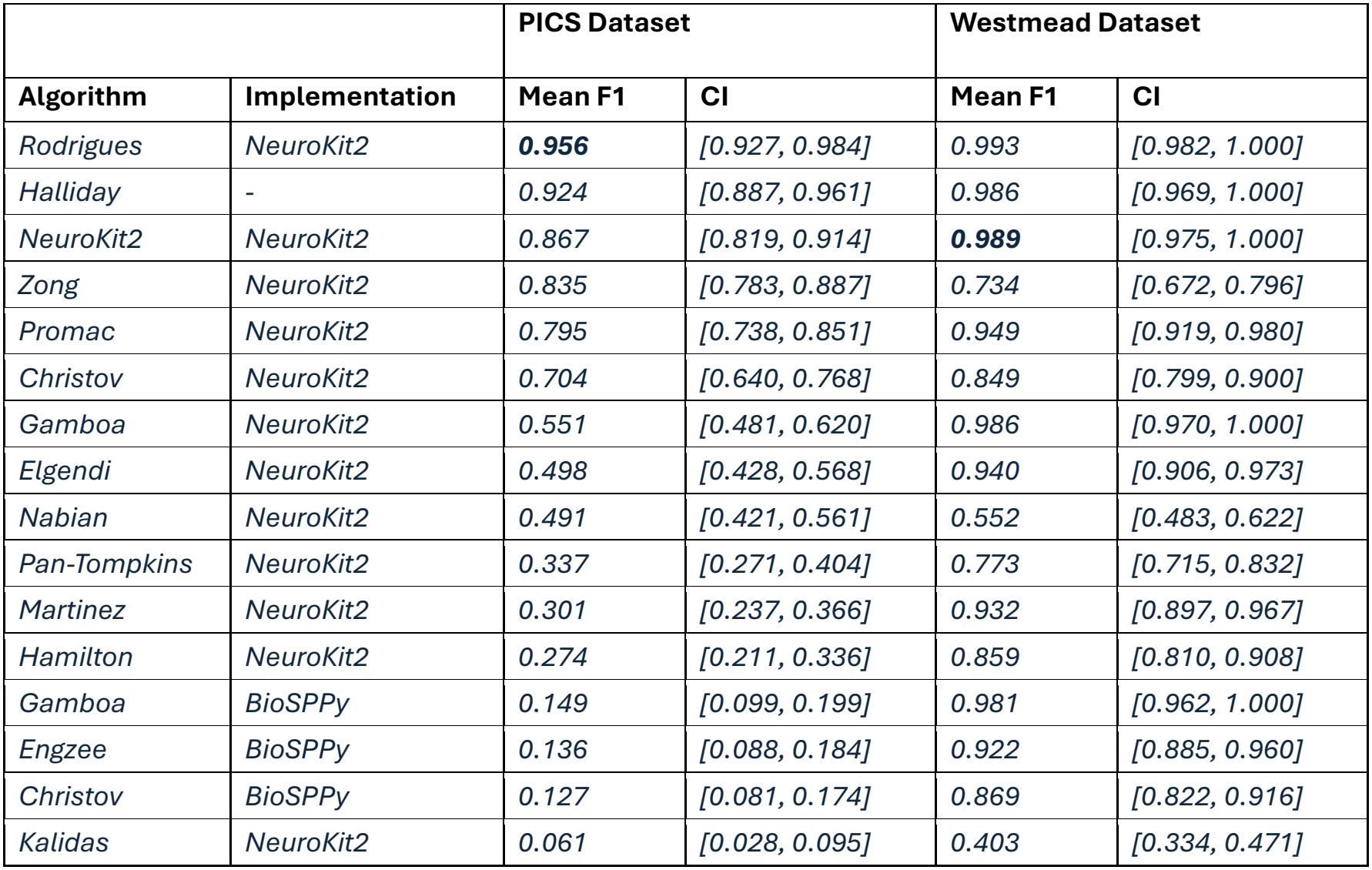
Evaluation measure (F1) for each algorithm.

|  |  | **PICS Dataset** |  | **Westmead Dataset** |  |
| **Algorithm** | **Implementation** | **Mean F1** | **CI** | **Mean F1** | **CI** |
|---|---|---|---|---|---|
| *Rodrigues* | *NeuroKit2* | ***0.956*** | *[0.927, 0.984]* | *0.993* | *[0.982, 1.000]* |
| *Halliday* | *-* | *0.924* | *[0.887, 0.961]* | *0.986* | *[0.969, 1.000]* |
| *NeuroKit2* | *NeuroKit2* | *0.867* | *[0.819, 0.914]* | ***0.989*** | *[0.975, 1.000]* |
| *Zong* | *NeuroKit2* | *0.835* | *[0.783, 0.887]* | *0.734* | *[0.672, 0.796]* |
| *Promac* | *NeuroKit2* | *0.795* | *[0.738, 0.851]* | *0.949* | *[0.919, 0.980]* |
| *Christov* | *NeuroKit2* | *0.704* | *[0.640, 0.768]* | *0.849* | *[0.799, 0.900]* |
| *Gamboa* | *NeuroKit2* | *0.551* | *[0.481, 0.620]* | *0.986* | *[0.970, 1.000]* |
| *Elgendi* | *NeuroKit2* | *0.498* | *[0.428, 0.568]* | *0.940* | *[0.906, 0.973]* |
| *Nabian* | *NeuroKit2* | *0.491* | *[0.421, 0.561]* | *0.552* | *[0.483, 0.622]* |
| *Pan-Tompkins* | *NeuroKit2* | *0.337* | *[0.271, 0.404]* | *0.773* | *[0.715, 0.832]* |
| *Martinez* | *NeuroKit2* | *0.301* | *[0.237, 0.366]* | *0.932* | *[0.897, 0.967]* |
| *Hamilton* | *NeuroKit2* | *0.274* | *[0.211, 0.336]* | *0.859* | *[0.810, 0.908]* |
| *Gamboa* | *BioSPPy* | *0.149* | *[0.099, 0.199]* | *0.981* | *[0.962, 1.000]* |
| *Engzee* | *BioSPPy* | *0.136* | *[0.088, 0.184]* | *0.922* | *[0.885, 0.960]* |
| *Christov* | *BioSPPy* | *0.127* | *[0.081, 0.174]* | *0.869* | *[0.822, 0.916]* |
| *Kalidas* | *NeuroKit2* | *0.061* | *[0.028, 0.095]* | *0.403* | *[0.334, 0.471]* |

On the Westmead dataset, most algorithms achieved high performance, exceeding an F1 score of 0.90 (9 of 16 including Halliday). The highest performing included Rodrigues F1 = 0.993 (95% CI 0.982-1.000), the default NeuroKit2 implementation F1 = 0.989 (95% CI 0.975-1.000), Halliday F1 = 0.986 (95% CI 0.969-1.000) and the NeuroKit2 implementation of Gamboa F1 = 0.986 (95% CI 0.970-1.000). In contrast, the Nabian and Kalidas algorithms exhibited substantially lower performance, with F1 scores below 0.60.

On the PICS dataset, overall performance declined markedly for many algorithms. Rodrigues and Halliday algorithms remained the highest performing methods F1 = 0.956 (95% CI 0.927-0.984) and F1 = 0.924 (95% CI 0.887-0.961). A number of the algorithms demonstrated variation in F1 between the two datasets. For example, the Pan-Tompkins implementation showed a substantial drop in F1 score from 0.773 on the Westmead dataset to 0.337 on the PICS dataset. Only the Halliday and Rodrigues algorithms exhibited an F1 score above 0.90 on the PICS dataset with ten of the algorithms demonstrating an F1 score below 0.60. A consistent pattern observed across the majority of published methods was the reduction in performance on the PICS dataset relative to the Westmead dataset. The Westmead recordings, sampled at 1,000 Hz, produced higher and more stable F1 scores across the majority of algorithms compared to the PICS recordings.

### Speed-accuracy trade-off

A trade-off between processing speed and detection accuracy is displayed in figures 2 and 3. The Halliday algorithm is highlighted in blue.

**Figure 2.**
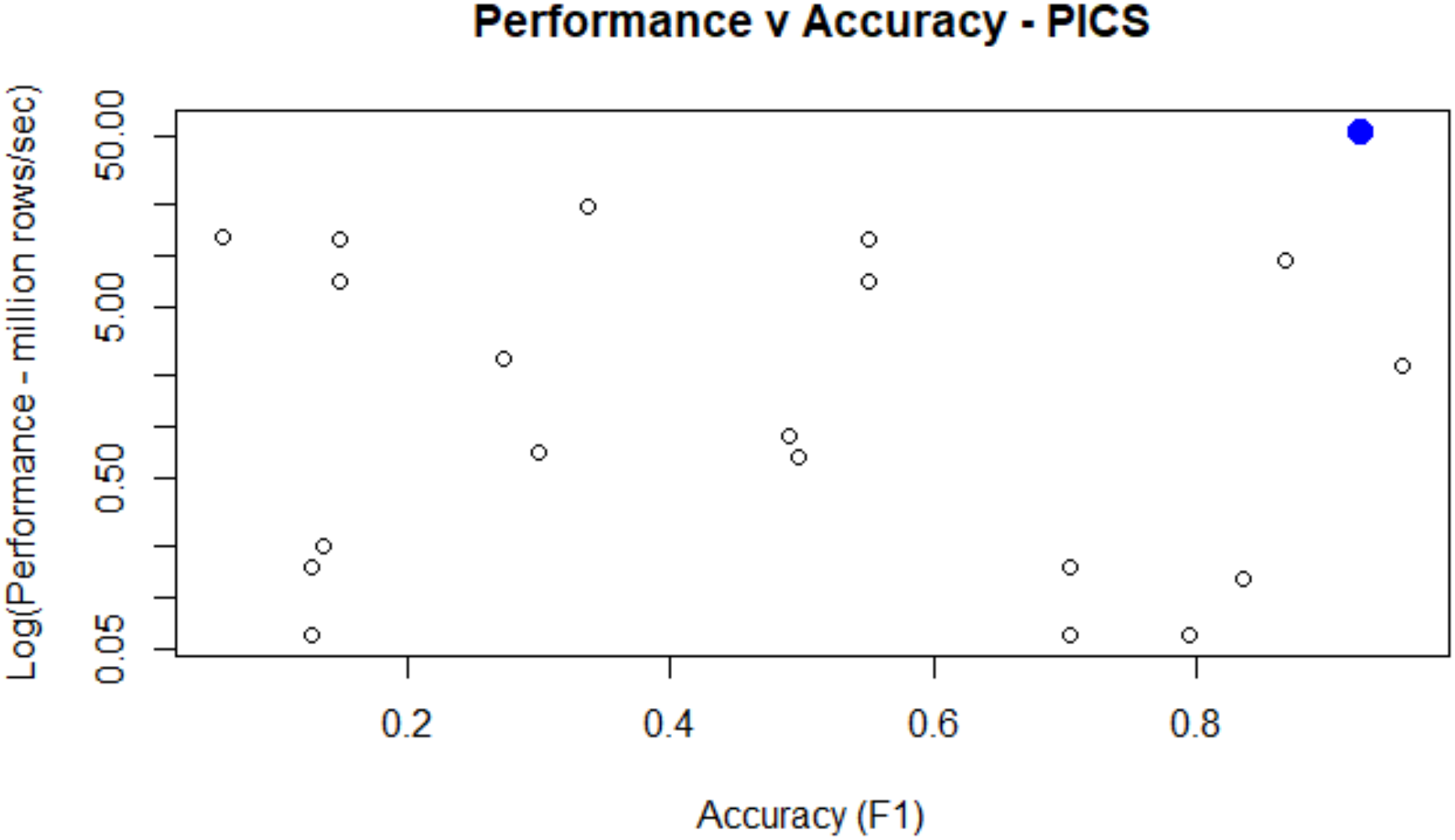
Performance v accuracy - PICS.

**Figure 3.**
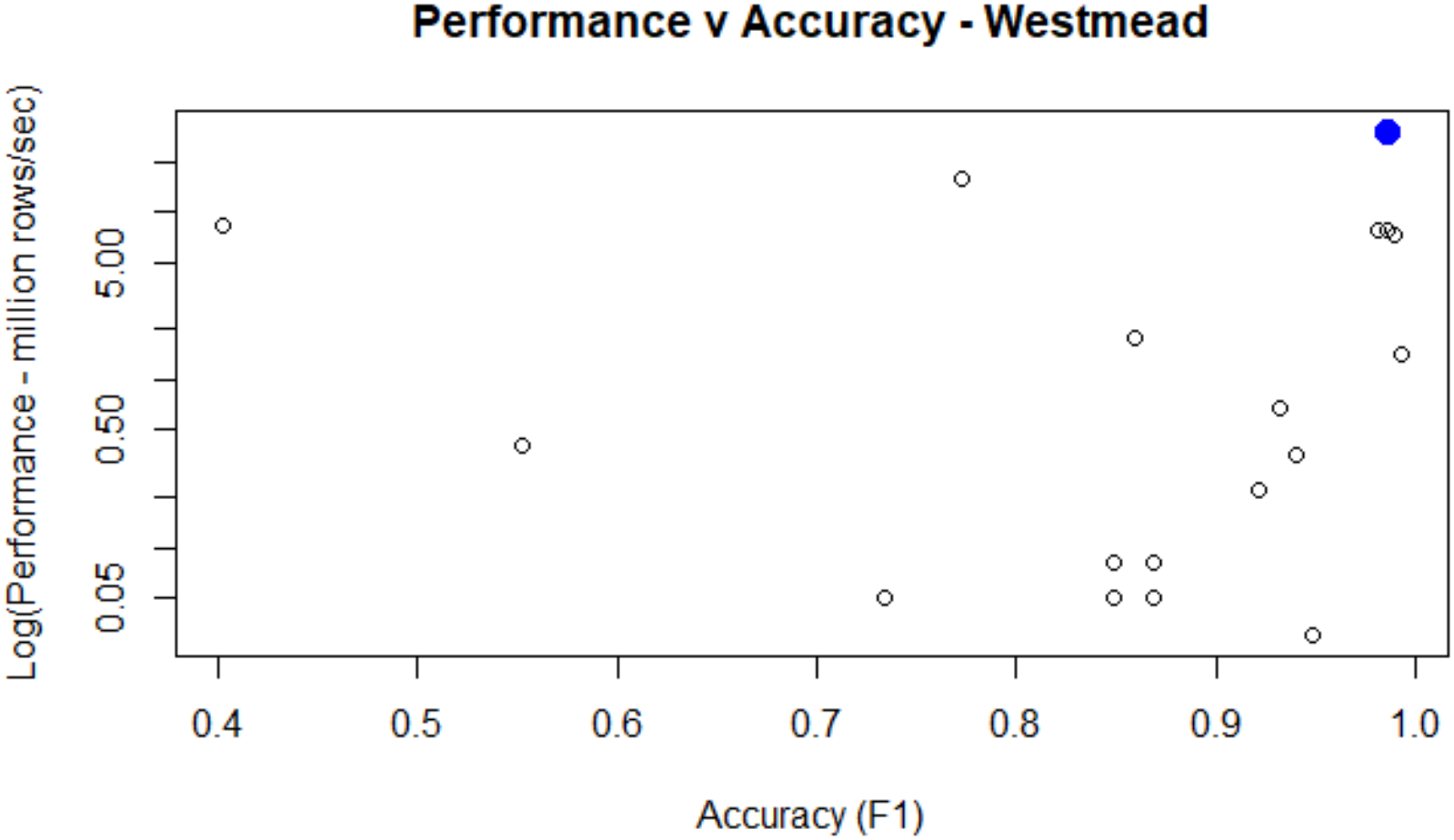
Performance v accuracy – Westmead.

## Discussion

A key factor for implementing these algorithms in real-time is the trade-off between execution speed and accuracy. Faster algorithms, such as Pan-Tompkins, achieved high execution speed but often at the cost of reduced detection accuracy, particularly in the PICS dataset. Conversely, the most accurate algorithms, including Rodrigues, demonstrated substantially slower execution times. This trade-off is consistent with prior work in ECG signal processing, where increased algorithmic complexity often improves detection performance at the cost of computational efficiency [27].

The Halliday algorithm demonstrated both high accuracy and execution speed, achieving F1 scores above 0.90 on both datasets while maintaining execution speeds substantially higher than many of the more computationally intensive approaches. The use of a sliding window approach would enable implementation with minimal memory overhead. This approach differs from many existing implementations, which rely on processing complete signal vectors and may therefore be less suitable for continuous monitoring scenarios [14] [13].

The variability in algorithm performance highlights the importance of signal characteristics such as sampling frequency. In general, the benchmark algorithms performed better with higher sampling rates of 1,000 Hz, as seen in the Westmead dataset, compared with the PICS dataset (250-500 Hz). Lower sampling rates reduce temporal resolution, meaning that small errors in peak localisation correspond to larger timing inaccuracies. Consequently, any error in precisely locating an R-peak would result in that error being multiplied by a factor of 2 or 4 compared with the Westmead dataset. Despite the lower sampling rate in PICS, the Halliday algorithm was less affected than most comparators. This may be due to the additional step in the algorithm that takes an estimated location of a peak and searches the original signal from 15 samples before to 15 samples after the estimate to find the position of the actual maximum value.

Physiological differences between adult and preterm populations may also contribute to the observed variation in performance. The typical heart rate for preterm infants is substantially higher than that of adults. The normal heart rate range for adults is 60-100 beats/min [28] while for preterm infants it is between 130 and 185 beats/min [29]. The published algorithms tested were not optimised for this difference in heart rate range which may have contributed to the difference in performance.

The minimum required real-time execution rate would be 1,000 samples/second to accommodate a 1,000 Hz signal. This translates to an execution rate of 0.001 million samples/second. While it would seem at first examination that all the algorithms would meet this threshold, there is often a need to process multiple signals simultaneously. In addition, these results were achieved on a high-end workstation. A lower specification platform would see a reduction in performance.

The algorithms implemented in the libraries were designed to read an entire vector of ECG values and hold them in memory. This imposes some limitations on the size of the dataset which is dependent on both the hardware and software environment. In addition, there is no facility for a real-time approach which would enable continuous operation and no limit in data size. Some of the algorithms can and have been implemented in real-time although execution speed information from the original publications is scant.

Although not examined in this study, the Halliday algorithm can be implemented using a streaming approach. While in this study each ECG file was read into memory in order to remove IO constraints from timing, the proposed algorithm allows for incremental processing without requiring the full dataset to be read in advance.

This study is limited by a relatively small sample size with data originating in only two sites. Further work would be required to establish generalisability. There may be annotation bias since PICS truth came from a modified Pan-Tompkins algorithm while Westmead was derived from LabChart® plus manual correction. A further limitation is the use of a different programming language when comparing the execution speed of the Halliday algorithm to the other algorithms. It is possible that the speed difference could be at least in part explained by the difference in technology. On the other hand, the magnitude of the difference is large enough to suggest that it is not solely attributable to a difference in programming language. The Halliday algorithm purposely did not include a pre-processing stage which may prove a limitation with poorer quality signals.

## Conclusion

Detection accuracy fell substantially on the PICS dataset for most established algorithms, and only the Halliday and Rodrigues algorithms exceeded an F1 score of 0.90 on both datasets. The datasets differed in sampling rate, annotation method, signal quality and record length, so the cause of the accuracy drop cannot be attributed to any single factor. The Halliday algorithm achieved high accuracy on both datasets at substantially higher processing speed than Rodrigues, the only comparator with similar accuracy on PICS.

## Data Availability

All data produced in the present study are available upon reasonable request to the authors

## Statements

### Author contributions

Robert Halliday Conceptualisation, methodology, software development, writing of the original draft, review and editing.

Jessican Rahman Conceptualisation, methodology, software, resources, writing, review and editing.

Sankalp Khanna Conceptualisation, methodology, review and editing Murray Hinder: Conceptualisation, methodology, review and editing. Sabrina Schaly: Writing, review and editing..

Alistair McEwen: Conceptualisation, writing, review, editing, supervision and final approval.

Mark Tracy: Conceptualisation, writing, review, editing, project administration, supervision and final approval.

#### Funding / financial disclosure

The authors received no specific funding for this work.

#### Ethics approval and consent

The study was approved by the Sydney Children’s Hospitals Network Human Research Ethics Committee (2021/ETH00824). As the dataset was deidentified, individual patient consent was waived.

#### Data availability

De-identified data may be available on reasonable request.

## Acknowledgements.

We acknowledge funding support from a PhD Australian Government Research Training Program (RTP) Scholarship awarded to Robert Halliday. The funders had no role in study design, data collection, data analysis, data interpretation, or writing of the manuscript.

